# Three-Month Metabolic–Inflammatory Phenotype and Short-Term Vascular Events After Ischemic Stroke: A Landmark Cohort Study with Temporal Validation and Calibration Updating

**DOI:** 10.64898/2026.12.21.26370985

**Authors:** Weijia Fu, Yuan Jin, Jin Yang, Mingli He

## Abstract

**Background:** Insulin resistance and inflammation each predict vascular events after stroke, but whether their combination, measured once the acute stress response has settled, adds useful risk information is unknown.

**Methods:** We followed 541 patients admitted with acute ischemic stroke within 7 days of onset between January 2024 and October 2025, using telephone calls and identity-card or insurance linkage every six months (median follow-up 12.5 months). Patients were typed at baseline and at 3 months by HOMA-IR (≥2.5) and high-sensitivity C-reactive protein (≥3 mg/L). In a 3-month landmark cohort of 369 patients with 80 events, we fitted Cox models for major adverse cardiovascular and cerebrovascular events (MACCE), tested the model in a later admission cohort, corrected for optimism by bootstrap, and recalibrated predicted risks before decision curve analysis.

**Results:** Compared with patients who never reached the double-high phenotype, those who remained double-high had the highest hazard (0.49).*HR* 3.65, 95% *CI* 1.76–7.59); newly double-high (1.92, 1.04–3.55) and resolving (2.82, 1.50–5.32) phenotypes also carried excess risk. The model ranked patients poorly: the C-index fell from 0.681 apparent to 0.613 after optimism correction and 0.529 in temporal testing. Raw predictions overestimated risk; after recalibration the slope reached 1.03 and the Brier score fell from 0.339 to 0.157, with a net benefit of 2.8–3.8 events per 100 patients at threshold probabilities of 20–30%. Assigning events to all patients lost to follow-up reversed the association for the newly double-high phenotype (*HR*=0.49)

**Conclusions:** A double-high metabolic–inflammatory phenotype at 3 months marks patients at higher short-term vascular risk, but the model discriminates weakly and becomes useful for stratification only after recalibration. External validation is needed before clinical use.

**Key messages:** *What is already known on this topic:*

- Insulin resistance and inflammation each predict vascular events after stroke, but they are usually modelled as separate covariates.
- Measurements taken during the acute stress response may not reflect the patient’s underlying metabolic state.

*What this study adds:*

- A double-high metabolic–inflammatory phenotype fixed at 3 months carries the highest short-term vascular risk, with an orderly gradient across phenotypes.
- The model discriminates weakly (optimism-corrected C-index 0.613; temporal test 0.529); net benefit of 2.8–3.8 events per 100 patients appears only after recalibration.

*How this study might affect research, practice or policy:*

- Phenotype-based stratification should be recalibrated before use and validated externally; prospective cohorts should re-type patients at each visit rather than carry a single classification forward.

## Introduction

Stroke remains the leading cause of death and disability among Chinese adults,[1] and recurrent vascular events are common despite current secondary prevention.[2] Insulin resistance and low-grade inflammation drive atherosclerosis through partly shared immune-metabolic pathways,[3-5] and immunometabolic crosstalk is increasingly recognised in cardiovascular disease,[4] yet most cohort studies have entered HOMA-IR and C-reactive protein as separate covariates[6,7] or as quartiles of a continuous distribution.[8,9] Few have asked whether patients who are high on both axes differ from those high on only one, and whether that distinction survives the acute phase of stroke. Additive scores such as ESSEN count risk factors rather than capturing this interaction,[10] and their calibration drifts when applied outside the derivation cohort.[11]

Sampling time matters here. The stress response to acute stroke raises both HOMA-IR and hs-CRP transiently, so a measurement taken on admission may reflect the insult rather than the patient’s underlying metabolic state, and a phenotype defined after an event cannot predict that event.[8,9,12] We therefore fixed the exposure at 3 months and counted only events occurring afterwards, a landmark design that removes the timing problem by construction.[13] The design has its own cost: patients who die or have an event before 3 months never enter the analysis, and the phenotype may lose relevance as follow-up lengthens. Both are examined below.

Prognostic models in stroke often discriminate poorly and calibrate worse,[14,15] so we treated validation and recalibration as part of the analysis rather than as repairs. Our question was narrower than whether the metabolic–inflammatory phenotype (MIT) predicts events: we asked whether the phenotype carries independent risk information, how much of the apparent performance survives internal and temporal testing, and whether recalibrated risks translate into net benefit at clinically plausible thresholds.

## Methods

### Design and ethics

This retrospective cohort follows the STROBE and TRIPOD statements (complete checklists in the separate STROBE_TRIPOD_Checklist file; summary in Supplement S3).[16,17] The study was approved by the institutional ethics committee [redacted for peer review] (approval number [redacted for peer review]) for records from January 2024 to October 2025, with consent waived for the retrospective phase; records were de-identified before analysis. The prospective validation phase obtained written consent and will be reported separately. Registration: [redacted for peer review] (retrospective). The funder had no role in design, analysis, writing, or submission.

### Patients

We included patients aged 35 years or older admitted within 7 days of onset who met the 2023 Chinese guideline criteria for AIS,[18] with a TOAST classification of large-artery atherosclerosis (LAA) or small-vessel occlusion (SVO) and complete records. We excluded cardioembolic and other determined etiologies, active infection, active malignancy, estimated glomerular filtration rate (eGFR) below 30 mL/min/1.73 m^2^, immunosuppressant or glucocorticoid use within 3 months, and more than 20% missing key data. Of 1511 screened patients, 970 were excluded; the screening log is not part of the analysis dataset and awaits author verification. Ten of the 541 enrolled patients had no follow-up record, leaving 531. Three records coded as transient ischaemic attack (TIA) were retained in the main analysis and removed in a sensitivity analysis (n=368). A total-cohort sample size of about 538 was targeted for a 30% cumulative incidence, 2.0, α 0.05 and 90% power (Supplement S4); this is distinct from the landmark cohort, which contributed 80 events for 11 parameters (events per variable, EPV ≈7.3, below the conventional threshold of 10[19]), so subgroup results are exploratory.*HR*

### Phenotype and laboratory measures

Fasting samples were drawn within 24 h of admission and at 3 months (median 3.1 months from admission) and retrieved from the electronic record; assay platforms and quality control are listed in Supplement S4. The hs-CRP lower limit was 0.2 mg/L; 40 baseline values fell below it and were analysed as recorded, without imputation, with an exclusion sensitivity analysis (n=492).

HOMA-IR = fasting plasma glucose (FPG, mmol/L) × fasting insulin (mIU/L) / 22.5 (1)[20]

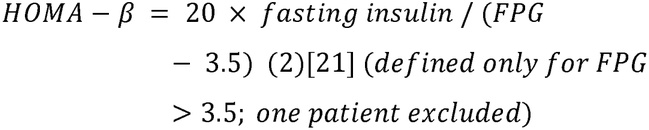

Using cutoffs of 2.5 for HOMA-IR and 3.0 mg/L for hs-CRP,[22] patients were classed as M (IR high, inflammation low), I (IR low, inflammation high), T (both high) or untyped (both low). Incident T denotes a baseline non-T patient who reached T at 3 months. For the trend test we coded untyped 0, M/I 1 and T 2.

### Vascular assessment and endpoints

Polyvascular disease meant ≥50% stenosis in at least two of three beds (cerebrovascular, coronary, lower-limb), read blindly by two readers with a third adjudicating disagreement. MACCE comprised all-cause death, nonfatal myocardial infarction (Fourth Universal Definition) and nonfatal stroke; only first events counted, adjudicated by a blinded three-member committee. Because the components differ in severity, we report them separately[23] and fitted component-specific models (Supplement S6).

### Follow-up

Follow-up combined telephone contact with identity-card and insurance linkage (readmissions, outpatient visits, death registries and linked records) every six months, within a ±1-month window. Median follow-up was 12.5 months (3.2–19.8; maximum 32.5), with data cut on 30 October 2026. Loss to follow-up meant no completed visit (10 patients, 1.8%). Complete 3-month laboratory panels were available for 476 patients (89.6%); missingness at random cannot be verified and is stated as an assumption.*IQR*

### Statistics

*AnalysesusedR4*.*2*.*0(survivalpackage; Efronties); everyestimatewasrecomputedindependentl*

*−patientcoortandlandmarkassociationsinte369*

*−patientcoort, adjustingforage, sex, bodymassindex(BMI), smoking, ypertension, diabetes, d*

*−preventiondrugs. ProportionalazardswerececkedwitScoenfeldresiduals. l24JIncrementalva*

*−index, integrateddiscriminationimprovement(IDI)andcontinuousnetreclassificationimprov*

*−eventcomponents)l25,26Jandbydecisioncurveanalysis(DCA), netbenefit*

*= true - positivefraction - false - positivefraction x pt/(1*

*−pt)(3), l27Jwitteendoffollow - up(29*.*5monts; eventrate21*.*7*

*Three analyses were prespecified (code and outputs in Supplement S9). First, temporal valida*

*−186, 52 events) and test on 2025 admissions (n*

*−183, 28 events). Second, optimism correction by 200 bootstrap replicates (B*

*−200), subtracting the mean difference between bootstrap*

*−apparent and bootstrap*

*−original performance. Third, calibration updating by logistic recalibration of the linear pr*

*−a + /3*

*·logit(p_raw) (4), following the calibration hierarchyl15J and performance framework; l14J*

*± 10%, exclusion of follow - up shorter than 6 months, worst - and best*

*−case assignment of outcomes to patients excluded from the landmark, inverse probability*

*/ smoking and truncations of 5 and 20), l29J an M reference category, continuous and interac*

*−limit hs - CRP and of TIA records, TOAST strata, hs*

*−CRP on log and quartile scales, mutual adjustment for HOMA*

*−βa second landmark at 6 months, and component endpoints. An E*

*−value quantified the strength of unmeasured confounding needed to explain the main association*.

*−sided at*

*< 0*.*05; subgroup interactions were exploratory and uncorrected. P*

## Results

### Cohort and baseline

Of 541 enrolled patients, 531 were followed. Median age was 68.0 years ( 61–74) and 290 (53.6%) were men; 156 were M, 98 I, 123 T and 164 untyped. The T group had the highest BMI, HOMA-IR and hs-CRP (all <0.001) and the highest prevalence of hypertension (69.1%, *IQRPP*=0.058); other comparisons were null (Supplement S11). MACCE occurred in 125 patients (23.5%): 83 strokes, 39 infarctions and 1 death, a rate of 21.55 per 100 person-years (95% *CI* 17.91–25.72). The median time to event was 5.8 months, and 37 events occurred within 3 months (Figure 1).

**Figure 1.** Patient flow: 1511 screened, 541 enrolled, 531 followed, 369 in the 3-month landmark cohort, 80 post-landmark MACCE.

### Polyvascular disease

Seventy-six patients (14.0%) had polyvascular disease: 25.2% of T versus 12.2% of M, 10.2% of I and 9.8% of untyped (χ^2^=16.83, <0.001). The adjusted odds ratio for T was 3.39 (1.69–6.78) (Supplement S12; bed composition and transitions in Figure 2). Dyslipidemia separated perfectly (every polyvascular patient was dyslipidemic) and was dropped from the main model; a Firth-penalised fit gave 3.25 (1.65–6.39) for T (Supplement S2).*P*

**Figure 2.** (A) Vascular-bed involvement by phenotype. (B) Transitions from baseline to 3 months (n=369).

### Landmark cohort and transitions

The landmark cohort comprised 233 persistent non-T, 45 T-to-non-T, 35 persistent T and 56 incident T patients, with 80 events and incidences of 14.2%, 35.6%, 40.0% and 30.4% respectively (4×4 table in Supplement S1). The 55 patients without complete 3-month labs differed modestly from the 476 with complete panels in BMI, diabetes and T proportion (=0.049–0.092).*P*

### Associations with MACCE

At baseline, T carried a hazard ratio of 3.14 (1.83–5.41), and the ordinal trend was 1.82 per level (1.39–2.39). In the landmark cohort, persistent T (3.65, 1.76–7.59), incident T (1.92, 1.04–3.55) and T-to-non-T (2.82, 1.50–5.32) all remained associated with MACCE after adjustment (Table 1; full coefficient set in Supplement S8); the log-rank test gave χ^2^=20.93 (<0.001; Figure 3) and the global proportional-hazards test >0.99. Adding the four drugs moved the estimates little (3.70/2.01/2.71). The E-value was 6.76. Component models showed associations for both stroke (persistent T 2.59, 1.07–6.28) and infarction (7.04, 2.00–24.75) (Supplement S6). Effects were larger in SVO than LAA, but the interaction was underpowered and is reported descriptively.*PP*

**Figure 3.** Cumulative MACCE incidence by transition pattern (log-rank χ^2^=20.93, *P*<0.001), shown to 24 months with numbers at risk; not a competing-risk cumulative incidence function.

### Discrimination and validation

The apparent C-index rose from 0.573 (traditional factors) to 0.655 with baseline MIT and 0.681 with dynamic MIT (Δ 0.106, 0.012–0.196; =0.024). Bootstrap optimism was 0.059, giving a corrected C-index of 0.613; ten-fold cross-validation gave 0.549. In temporal testing the C-index was 0.529 for the dynamic model and 0.488 for the traditional model (training C-index 0.695; 28 test events). At the end-of-follow-up horizon IDI was 0.0701 (0.0274–0.1099; =0.002), driven by the non-event component (NRI 0.0487, <0.001) rather than the event component (0.0213, =0.254); at 12 months IDI was 0.0260 (=0.106). Discrimination was weak in every internal and temporal check, and the gain over traditional factors in the test cohort (ΔC 0.041) is small relative to its uncertainty.*PPPPP*

### Calibration and net benefit

Raw dynamic predictions overestimated risk: decile slope 0.57, recalibration intercept −1.80 (−2.15 to −1.45) and slope 0.57 (0.33–0.75), Brier 0.3391 (0.3117– 0.3650). Recalibration (α=−1.80, β=0.543) brought the decile slope to 1.03 and the Brier score to 0.1573 (Table 3, Figure 4B). On raw risks the decision-curve difference versus the traditional model was 0.0034 (0.0000–0.0075) at a 20% threshold; on updated risks it was 0.0278 at 20% and 0.0379 at 25–30%, i.e. 2.8–3.8 events per 100 patients, positive across 15–30% (Figure 4C). The net benefit therefore depends on recalibration; raw probabilities should not be used as they stand.

**Figure 4.** (A) C-index, apparent and corrected, with the temporal test value. (B) Decile calibration before and after updating. (C) Decision curves on raw and updated risks. Panel letters in bold 12 pt.

### Sensitivity analyses and the prediction window

Estimates for persistent T were 4.05 and 3.16 under lower and higher cutoffs, 2.39 after excluding follow-up under 6 months, and 3.54 (1.59–7.87) under IPCW. Assigning events to all excluded patients left persistent T significant (2.28) but reversed incident T (0.49); assigning none gave 3.52. Adding polyvascular disease gave 3.69, an M reference 2.06, excluding TIA records 3.66 and excluding below-limit hs-CRP 3.24. The categorical model fitted better than the continuous one (AIC 743.33 vs 751.19); the HOMA-IR × hs-CRP interaction was null (=0.213; likelihood-ratio =0.194). At a second landmark of 6 months the persistent-T estimate fell to 1.34 (=0.672) while incident T (2.35) and T-to-non-T (2.77) persisted (Supplement S6). No subgroup interaction reached significance; the smoking stratum was too sparse to interpret (Table 2, Figure 5).*PPP*

**Figure 5.** Subgroup forest plot with event counts, log hazard-ratio axis, reference line at 1 and truncation arrows; sparse strata shown in grey.

## Discussion

In this cohort, patients whose metabolic and inflammatory markers were both high at 3 months had the highest short-term vascular risk, and the risk gradient across phenotypes was orderly. The association extended to both stroke and infarction, consistent with a pan-vascular process rather than a cerebral one. The more consequential finding is about the model rather than the phenotype: discrimination was weak once optimism and temporal drift were accounted for, and the apparent clinical value appeared only after recalibration. We therefore describe MIT as a marker that stratifies risk once its probabilities are corrected, not as a prediction rule ready for use.

Several features of the data plausibly explain the weak discrimination. Eighty events for eleven parameters leaves little information per coefficient; the composite endpoint mixes outcomes of different severity and determinants; a single centre supplies a narrow case-mix; one measurement per axis carries nondifferential error; and the 2025 test cohort differed from the 2024 training cohort (event rate 15.3% vs 28.0%). The test-cohort increment of 0.041 over traditional factors is directionally consistent but, with 28 events, cannot be distinguished from noise. None of this is repaired by recalibration, which fixes the scale of predicted risk, not the ordering of patients. External, multicentre validation remains the only way to settle whether the phenotype travels.

The biology is nonetheless coherent. Jin et al. found that inflammation partly mediates the effect of insulin resistance on prognosis,[30] and the individual-participant analyses of McCabe et al. show that the prognostic signal of inflammatory markers depends on when they are measured.[6,31] Our baseline hs-CRP carried a stronger continuous signal than the 3-month value (per-1.47 vs 1.19), yet the 3-month categorical phenotype remained independently associated with events — the pattern expected if acute stress inflates the continuous measure while the combined phenotype reflects a steadier underlying state. Ago et al. reported that insulin resistance predicted functional outcome rather than early recurrence,[9] a reminder that metabolic axes are endpoint-specific; the joint-phenotype analyses of Kiyohara et al. and Gao et al. support reading the two axes together rather than separately.[21,32] We did not test mediation (required inputs and assumptions are listed in Supplement S5): the no-unmeasured-confounding assumption cannot be checked here, and the change in the T estimate after adjusting for polyvascular disease (3.65 to 3.69) is offered only as directional evidence of a shared upstream driver.*SD*

The prediction window deserves emphasis. At a 6-month second landmark the persistent-T association had largely disappeared, whereas incident and resolving phenotypes persisted. If the double-high state marks a relatively early post-stroke window of vulnerability, then a phenotype measured once at 3 months cannot serve longer horizons, and prospective studies should re-type patients at each visit rather than carry the baseline classification forward.

Appraised against PROBAST,[33] and noting that only internal (bootstrap, cross-validation) and temporal validation were performed, with no external validation cohort, the main threats are selection of healthy survivors into the landmark; unknown reliability of a single measurement; under-ascertainment of mild out-of-hospital events, which the worst-case scenario shows can reverse the incident-T estimate; and an analysis domain with low EPV, complete-case handling, weak temporal validation and dependence on recalibration. Bootstrap correction, IPCW, medication and cutoff sensitivities, component models, the E-value of 6.76 and recalibration bound these threats but do not remove them.

Limitations follow from the design: one centre, no external cohort, weak discrimination, net benefit contingent on recalibration, and missing severity (National Institutes of Health Stroke Scale, NIHSS), function (modified Rankin Scale, mRS), ESSEN and 6-month laboratory data. With a single death, competing-risk subdistribution models are not estimable[34] and the composite cannot be extrapolated to mortality. The screening log and three TIA-coded records await verification, and the second landmark reuses the 3-month exposure, so part of its attenuation reflects exposure staleness.

In summary, a double-high metabolic–inflammatory phenotype at 3 months identifies patients at higher short-term vascular risk after ischemic stroke. After recalibration the phenotype supports modest net benefit for stratifying intermediate-to-high-risk patients, but its weak discrimination and single-centre origin mean it should remain a research tool until validated in multicentre prospective cohorts with repeated phenotyping and prespecified landmarks.

**Table 1.** Cox models for phenotype transition and MACCE (landmark cohort, n=369, 80 events). Full coefficients in Supplement S8.

| **Group (vs persistent non-T)** | Unadjusted *HR* (95%*CI*) | *P* | Adjusted *HR* (95%*CI*) | *P* | **+Polyvascular** | *P* | **+Medications** | *P* |
|---|---|---|---|---|---|---|---|---|
| Persistent T | 3.11 (1.66–5.84) | <0.001 | 3.65 (1.76–7.59) | <0.001 | 3.69 (1.78–7.65) | <0.001 | 3.70 (1.74–7.86) | <0.001 |
| Incident T | 1.94 (1.07–3.49) | 0.028 | 1.92 (1.04–3.55) | 0.038 | 1.98 (1.06–3.68) | 0.031 | 2.01 (1.06–3.81) | 0.032 |
| T-to-non-T | 2.97 (1.62–5.42) | <0.001 | 2.82 (1.50–5.32) | 0.001 | 2.81 (1.49–5.29) | 0.001 | 2.71 (1.42–5.18) | 0.003 |

**Table 2.** Sensitivity, validation and optimism analyses.

| **Analysis** | **n** | Persistent T *HR* (95%*CI*) | **Incident T** | **T-to-non-T** |
|---|---|---|---|---|
| Main landmark model | 369 | 3.65 (1.76–7.59) | 1.92 (1.04–3.55) | 2.82 (1.50–5.32) |
| Lower / higher cutoffs | 369 | 4.05 (2.02–8.10) / 3.16 (1.51–6.62) | 2.19 / 1.72 | 2.93 / 2.83 |
| Follow-up ≥6 months only | 282 | 2.39 (1.04–5.51) | 1.59 (0.83–3.05) | 2.51 (1.29–4.91) |
| IPCW | 369 | 3.54 (1.59–7.87) | 1.91 (1.00–3.67) | 2.87 (1.54–5.33) |
| Best / worst case for excluded patients | 531 | 3.52 / 2.28 | 1.94 / 0.49 | 2.87 / 0.61 |
| +Polyvascular / +medications | 369 | 3.69 / 3.70 | 1.98 / 2.01 | 2.81 / 2.71 |
| TIA records excluded | 368 | 3.66 (1.76–7.61) | 1.94 (1.05–3.59) | 2.83 (1.50–5.34) |
| Second landmark at 6 months | 286 | 1.34 (0.35–5.13) | 2.35 (1.18–4.67) | 2.77 (1.27–6.03) |
| Temporal test C-index | 183 | 0.529 dynamic / 0.488 traditional | — | — |
| Optimism-corrected C-index | 369 | 0.613 (apparent 0.681; optimism 0.059) | — | — |

**Table 3.** Calibration before and after updating (end-of-follow-up horizon).

| **Measure** | **Traditional raw** | **Dynamic raw** | **Dynamic updated** |
|---|---|---|---|
| Decile slope | 0.42 | 0.57 | 1.03 |
| Recalibration intercept (95%*CI*) | −1.84 (−2.29 to −1.40) | −1.80 (−2.15 to −1.45) | 0 by construction |
| Recalibration slope (95%*CI*) | 0.42 (0.26–1.03) | 0.57 (0.33–0.75) | 1 by construction |
| Brier (95%*CI*) | 0.3767 (0.3530–0.4027) | 0.3391 (0.3117–0.3650) | 0.1573 |
| DCA difference vs traditional, 20% threshold | — | 0.0034 (0.0000–0.0075) | 0.0278 |
| DCA difference, 25–30% thresholds | — | 0.0028–0.0058 | 0.0379 |

## Data Availability

All de-identified data and code generated in this study are available on Zenodo (DOI: 10.5281/zenodo.25052895). Raw clinical data are available from the corresponding author upon reasonable request, subject to ethics approval.

## Abbreviations

AIS: acute ischemic stroke
DCA: decision curve analysis
hs-CRP: high-sensitivity C-reactive protein
HOMA-IR: homeostasis model assessment of insulin resistance
IDI: integrated discrimination improvement
IPCW: inverse probability of censoring weighting
IR: insulin resistance
LAA: large-artery atherosclerosis
MACCE: major adverse cardiovascular and cerebrovascular events
MIT: metabolic– inflammatory phenotype
NRI: net reclassification improvement
SVO: small-vessel occlusion.

## Declarations

### Ethics approval

Approved by the institutional ethics committee [redacted for peer review]; consent waived for the retrospective phase; the prospective phase obtained written informed consent.

### Consent for publication

Not applicable; no identifiable individual data are presented.

### Availability of data and materials

The dataset contains patient-level information and is not publicly available. Access procedure: (1) ethics committee approval; (2) written application to the hospital research administration; (3) request to the corresponding author at [redacted for peer review]. Analysis code and seeds are provided in Supplement S4; the point-by-point response to prior reviews is a separate Response_to_Reviewers file.

### Authors’ contributions

WF: investigation, data curation, formal analysis, writing – original draft. YJ: investigation, data curation, validation, writing – review & editing. JY: conceptualization, resources, supervision, project administration, writing – review & editing. MH: investigation, data curation, validation, funding acquisition, writing – review & editing. Corresponding author: MH ([redacted for peer review]).

## Acknowledgements

We thank the ethics committee, neurology, clinical laboratory and imaging departments of the First People’s Hospital of Lianyungang for support, and the patients and their families for participation.

**Acknowledgements**

We thank the ethics, neurology, laboratory and imaging departments of the participating hospital and the patients and their families.

## Tables

Table 1 (baseline characteristics by phenotype, n=541) is provided as Supplement S11.

Table 2 (adjusted logistic regression for polyvascular disease, n=541) is provided as Supplement S12.

