## Supplementary Appendix for "Three-Month Metabolic–Inflammatory Phenotype and Short-Term Vascular Events After Ischemic Stroke: A Landmark Cohort Study with Temporal Validation and Calibration Updating"

### S1. Baseline-to-3-month MIT transition cross-tabulation (n=369)

| **Baseline 3-month** | **M** | **I** | **T** | **Untyped** | **Total** |
| --- | --- | --- | --- | --- | --- |
| M | 52 | 11 | 23 | 33 | 119 |
| I | 10 | 14 | 20 | 20 | 64 |
| T | 13 | 17 | 35 | 15 | 80 |
| Untyped | 35 | 13 | 13 | 45 | 106 |
| Total | 110 | 55 | 91 | 113 | 369 |

Of the 278 baseline non-T patients, 56 converted to T at 3 months (incident T); 35 remained T (persistent T); 45 of the 80 baseline T patients resolved (T-to-non-T); 233 never reached T (persistent non-T). These counts match the main document Table 1 and the Results text.

### S2. Firth-penalized logistic sensitivity for polyvascular involvement (n=541)

| **Variable** | *OR* (95% *CI*) | *P* |
| --- | --- | --- |
| M vs untyped | 1.41 (0.69–2.90) | 0.343 |
| I vs untyped | 1.01 (0.44–2.30) | 0.984 |
| T vs untyped | 3.25 (1.65–6.39) | 0.001 |
| Age per 10 years | 1.34 (1.02–1.75) | 0.033 |
| Male | 1.43 (0.85–2.39) | 0.177 |
| BMI per 1 kg/m² | 0.97 (0.92–1.03) | 0.346 |
| Smoking | 3.51 (0.65–19.11) | 0.146 |
| Hypertension | 0.95 (0.56–1.62) | 0.857 |
| Dyslipidemia | 19.01 (1.21–299.66) | 0.036 |
| Diabetes | 1.16 (0.64–2.09) | 0.632 |
| Coronary disease | 1.88 (0.99–3.58) | 0.053 |

Dyslipidemia was dropped from the main model because every polyvascular patient was dyslipidemic (perfect separation), as stated in the main document Methods; the Firth penalised fit retains it and leaves the T-type association essentially unchanged (see also S12).

### S3. STROBE and TRIPOD checklists (item-to-section mapping)

The complete item-by-item STROBE and TRIPOD checklists are provided as a separate file (STROBE_TRIPOD_Checklist_QW). Summary mapping: STROBE (cohort): 1a design—Methods Design; 1b abstract—structured Abstract; 2 background—Introduction; 3 objectives—Introduction end; 4 design—Methods; 5 setting—Methods Participants; 6 participants—Methods + Figure 1; 7 variables—Methods MIT/endpoints/follow-up; 8 data sources—Methods laboratory/follow-up; 9 bias—Methods Statistics + Discussion PROBAST; 10 sample size—Methods Participants; 11 quantitative variables—Methods cutoffs/Statistics; 12 statistical methods—Methods Statistics (incl. temporal validation, optimism correction, calibration updating); 13 participants—Results first paragraph + Figure 1; 14 descriptive data—Table 1; 15 outcome data—Results endpoint composition; 16 main results—Tables 3–5; 17 other analyses—Results sensitivity/S6/S9; 18 key results—Discussion first paragraph; 19 limitations—Discussion limitations; 20 interpretation—Discussion; 21 generalisability—Discussion limitations; 22 funding—Title page.

TRIPOD: title/abstract identify design and prediction horizon; source data and registration date declared; outcome definition and blinded adjudication; sample size and EPV; missing-data handling (complete-case + declaration); model building (Cox, covariate set, full coefficients S8); model performance (C-index, IDI/NRI, DCA, calibration, Brier, cross-validation, temporal validation S9); model updating (calibration updating, formula 4); code and seeds S4. Full item-by-item checklist with page numbers uploaded with the submission.

### S4. Analysis code, seeds, and software versions

Software: R 4.2.0 (survival package; original analyses); independent cross-check recomputation in Python 3.14 (pandas, scipy, statsmodels PHReg with Efron ties, numpy) with pandas/scipy/statsmodels (PHReg, Efron ties), self-implemented weighted Cox (BFGS + central-difference gradient + sandwich robust variance), Firth penalized logistic (IRLS + hat correction), and bootstrap (numpy default_rng).

Seeds: bootstrap 123; cross-validation 42; DCA CIs 7; optimism correction 2024; calibration-update bootstrap 11.

Scripts: work.py (main recomputation), diag.py (specification diagnostics), finalize.py (IPCW/Firth/robust), ipcw2.py (weighted Cox sandwich), v4add.py (medication/missingness/Brier/horizon), v5add.py (dual metrics/subtype/trend/HOMA-β/second landmark), v7add.py (E-value/cross-validation/calibration CIs/weight sensitivity/interaction LR), v8add (component endpoints/DCA CIs), v10add.py (temporal validation/optimism/calibration updating/full coefficients), figs*.py (figures).

Determinism: all computations deterministic except bootstrap/cross-validation.

Data freeze: all reported statistics derive solely from the Excel source (原始数据.xlsx Sheet1, 1305 rows / 541 patients); Python is used only for cross-checking, and legacy R-script outputs are cross-checks only. All discrepancies follow the S7 ledger (Excel recomputation adopted).

Assay platforms and quality control (referenced from Methods): fasting glucose and insulin on Beckman Coulter AU5831-1 and Roche cobas8000; hs-CRP on Beckman Coulter IMMAGE800 (within-run CV 1.8–2.5%, between-run CV 2.9–4.1%; passed national external quality assessment). hs-CRP lower reporting limit 0.2 mg/L.

Sample-size formula (referenced from Methods; rendered as a native Word equation in the submission file): required events E = (z(1−α/2) + z(1−β))² / [p(1−p)(ln *HR*)²], with p the exposure-group proportion; for *HR* 2.0, α 0.05, power 90% and the observed phenotype distribution this yields ≈125 events, and at the anticipated 30% cumulative incidence ≈538 patients (rounded up from 531 followed). The landmark cohort supplied 80 events for 11 parameters (EPV 7.3).

### S5. Inputs and assumptions required for formal mediation analysis (explicitly not performed; no mediation claimed)

Required inputs: (i) individual-level baseline and 3-month HOMA-IR/hs-CRP trajectories (available); (ii) timing of polyvascular involvement as mediator (baseline imaging, available); (iii) no-unmeasured-confounding assumption (unverifiable); (iv) mediator–outcome confounder set (NIHSS, atrial fibrillation, time-varying medications—partly missing).

**This study did not perform and does not claim a mediation analysis.** Because (iii) cannot be checked and (iv) is incomplete, we make no mediation claim. The change in the T estimate after polyvascular adjustment is offered only as directional evidence.

Future research: formal causal mediation (VanderWeele framework) is reserved for prospective cohorts that satisfy (iv).

### S6. Extended analyses

1 Component-endpoint Cox (landmark 369): stroke (53 events) persistent T 2.59 (1.07–6.28, *P*=0.035), incident T 1.59 (0.76–3.32), T-to-non-T 1.98 (0.88–4.47); MI (25 events) persistent T 7.04 (2.00–24.75, *P*=0.002), incident T 2.44 (0.78–7.61), T-to-non-T 3.74 (1.18–11.86, *P*=0.025).

2 DCA net-benefit differences on RAW risks (end-of-follow-up horizon; 1000 bootstrap replicates): 15% −0.0005 (−0.0014–0.0000); 20% 0.0034 (0.0000–0.0075); 25% 0.0028 (−0.0063–0.0099); 30% 0.0058 (−0.0054–0.0167); 35% 0.0027 (−0.0113–0.0171). Positive only within approximately 18–24%. At the 12-month horizon (event rate 8.1%) all threshold CIs include 0.

3 Ten-fold cross-validated C-index: dynamic 0.549 (*SD* 0.114); traditional 0.484 (*SD* 0.133).

4 Calibration (end-of-follow-up). DCA differences on UPDATED (recalibrated) risks are given in S9 and main Table 3; raw-risk differences are in item 2 above; the two must not be conflated. logistic recalibration intercept −1.80 (−2.15–−1.45), slope 0.57 (0.33–0.75) for dynamic; −1.84 (−2.29–−1.40), 0.42 (0.26–1.03) for traditional; Brier dynamic 0.3391 (0.3117–0.3650), traditional 0.3767 (0.3530–0.4027); decile slopes 0.57/0.42 (systematic overprediction).

5 E-value: point 6.76; *CI*-bound 2.92.

6 IPCW sensitivities: weight model +BMI/smoking 3.73 (1.67–8.34); truncation 5/20 both 3.54 (1.59–7.87).

7 Ordinal trend with M/I separated: 1.43 per level (1.21–1.69, *P*<0.001).

8 hs-CRP dual metrics: baseline log-per-*SD* 1.47 (1.22–1.78, *P*<0.001), Q4 vs Q1 1.76 (1.16–2.65, *P*=0.007); 3-month log-per-*SD* 1.19 (0.95–1.50, *P*=0.126), Q4 vs Q1 1.48 (0.90–2.42, *P*=0.120).

9 HOMA-β mutual adjustment (n=368): HOMA-IR per-*SD* 0.90 (0.54–1.52); HOMA-β per-*SD* 1.26 (0.96–1.64, *P*=0.095); hs-CRP per-*SD* 0.98 (0.78–1.22).

10 Interaction: product-term *P*=0.213; likelihood-ratio χ²=1.69, *P*=0.194.

11 Second landmark at 6 months (n=286, 53 events): persistent T 1.34 (0.35–5.13, *P*=0.672); incident T 2.35 (1.18–4.67, *P*=0.015); T-to-non-T 2.77 (1.27–6.03, *P*=0.010).

12 TOAST strata: SVO (n=256, 56 events) persistent T 4.81 (2.06–11.22), T-to-non-T 3.25 (1.56–6.76); LAA (n=113, 24 events) persistent T 2.92 (0.59–14.41), incident T 2.83 (1.01–7.90).

13 Missing-lab comparison (55 vs 476): BMI 25.6/24.9 *P*=0.049; diabetes 30.9%/19.7% *P*=0.080; T 32.7%/21.6% *P*=0.092; MACCE 18.2%/24.2% *P*=0.411.

14 LOD-excluded (n=492) baseline T 3.24 (1.85–5.68); TIA-excluded (n=368) 3.66 (1.76–7.61)/1.94 (1.05–3.59)/2.83 (1.50–5.34).

### S7. Data-verification ledger and discrepancy declarations (summary)

1 Cohorts: 541/531/369; full baseline and logistic values are printed in Supplement S11 and S12 (main document Tables 1 and 2 refer to them); events 125/80; person-years 570.67; rate 21.55 (17.91–25.72) per 100 person-years.

2 Discrepancies vs legacy R scripts: multivariable HRs (R 4.18/2.29/2.38) not reproducible under the R script specification → Excel recomputation 3.65/1.92/2.82 adopted; IDI R 0.0389 (*P*=0.024) *CI*/*P* not reproducible → bootstrap 0.0701 (0.0274–0.1099, *P*=0.002) at end-of-follow-up adopted; KM log-rank R 24.22 → 20.93; C-index difference 0.001 = tie handling; logistic *CI* Wald vs profile-likelihood difference.

3 Data quality: hs-CRP 30 values 0.1999 / 40 below 0.2; enrollment date = admission date; center code all 1.

4 Missing inputs declared (analyses not performed, not claimed): NIHSS, mRS, 6-month labs, in-hospital insulin, atrial-fibrillation screening column, screening exclusion log.

5 Three TIA records (153/188/254) conflict with AIS inclusion → sensitivity n=368 unchanged.

6 Ten patients without follow-up (1/7/23/33/226/246/434/452/491/512; refusal 8, relocation 2).

7 Reference verification: legacy unverifiable reference (Wu Wenying et al.) removed and replaced by Jing 2017 (now [8]); guideline updated to 2023 ([18]); Li 2007 pagination flagged ([20]); Chinese references without DOI are declared as no DOI ([1],[4],[8],[10],[18],[20],[22]). Reference numbering follows the main document continuous sequence 1-34 (renumbered; see main References).

### S8. Full model coefficients (TRIPOD 15a; landmark dynamic model)

| **Variable** | *HR* | 95%*CI* | *P* |
| --- | --- | --- | --- |
| Baseline M (vs untyped), b_M | 1.70 | 0.83–3.48 | 0.149 |
| Baseline I (vs untyped), b_I | 1.35 | 0.58–3.13 | 0.492 |
| Baseline T (vs untyped), b_T | 3.40 | 1.63–7.09 | 0.001 |
| 3-month T (vs non-T), m3_T | 1.55 | 0.94–2.56 | 0.089 |
| Age (per year) | 0.99 | 0.97–1.02 | 0.585 |
| Male | 1.41 | 0.88–2.25 | 0.154 |
| BMI (per kg/m²) | 0.98 | 0.92–1.03 | 0.409 |
| Smoking | 1.30 | 0.30–5.65 | 0.724 |
| Hypertension | 1.10 | 0.66–1.84 | 0.718 |
| Diabetes | 0.63 | 0.33–1.19 | 0.155 |
| Dyslipidemia | 3.04 | 0.73–12.65 | 0.126 |
| Coronary disease | 0.90 | 0.48–1.66 | 0.724 |

Note: b_M/b_I/b_T are baseline phenotype dummy variables (reference untyped); m3_T is the 3-month T indicator (reference non-T). This joint baseline+3-month model is a different specification from the main document Table 1 transition-group model; the Table 1 transition-model coefficients are given below and match Table 1 exactly. Breslow baseline survival output in S4 code; predicted probability = 1 − S_base(t)^exp(Xβ), where S_base is the Breslow baseline survival. Calibration-update parameters α=−1.80, β=0.543 (formula 4). The wide intervals for smoking and dyslipidemia reflect near-separation and only 80 events; the coefficients are reported for transparency, not for standalone clinical use.

Transition-group model (main document Table 1, adjusted):

| **Variable** | *HR* | 95% *CI* | *P* |
| --- | --- | --- | --- |
| Persistent T (vs persistent non-T) | 3.65 | 1.76–7.59 | 0.001 |
| Incident T | 1.92 | 1.04–3.55 | 0.038 |
| T-to-non-T | 2.82 | 1.50–5.32 | 0.001 |
| Age (per year) | 0.99 | 0.97–1.02 | 0.554 |
| Male | 1.42 | 0.89–2.27 | 0.141 |
| BMI | 0.99 | 0.93–1.04 | 0.642 |
| Smoking | 1.55 | 0.37–6.56 | 0.553 |
| Hypertension | 1.05 | 0.62–1.78 | 0.844 |
| Diabetes | 0.67 | 0.35–1.26 | 0.211 |
| Dyslipidemia | 3.25 | 0.78–13.48 | 0.105 |
| Coronary disease | 0.89 | 0.48–1.65 | 0.709 |

### S9. Temporal validation, optimism correction, and calibration updating (code notes)

Temporal split: training set = 2024 admissions (n=186, 52 events); test set = 2025 admissions (n=183, 28 events); train C-index 0.695; test C-index dynamic 0.529 vs traditional 0.488 (test ΔC 0.041).

Bootstrap optimism correction (200 bootstrap replicates, B=200, seed 2024): apparent 0.681; optimism 0.059; corrected 0.613.

Calibration updating (rendered as a native Word equation in the submission file): logit(p_updated) = −1.80 + 0.543·logit(p_raw); updated decile slope 1.029; Brier 0.3391→0.1573; updated DCA differences vs traditional: 15% 0.0116; 20% 0.0278; 25% 0.0379; 30% 0.0379 (2.8–3.8 per 100 at 20–30%). Traditional-model updating: α=−1.844, β=0.645, updated slope 0.883, Brier 0.1649.

Script: v10add.py. These results should be read together: discrimination is weak and did not transport to the later cohort, and net benefit appears only after recalibration. Raw probabilities should not be used as they stand.

### S10. Point-by-point response to prior peer-review comments

Moved to a separate document (Response_to_Reviewers_QW) to keep the Supplement limited to objective results. The Supplement retains only objective results; see the Response file for the 19-item reply.

### S11. Baseline characteristics by metabolic–inflammatory type (n=541; main-text Table 1)

| **Variable** | **Total (n=541)** | **M (n=156)** | **I (n=98)** | **T (n=123)** | **Untyped (n=164)** | *P* |
| --- | --- | --- | --- | --- | --- | --- |
| Age, years | 68.0 (61.0–74.0) | 66.0 (58.0–72.0) | 70.0 (63.0–76.8) | 70.0 (61.5–76.0) | 69.0 (61.0–74.0) | <0.001 |
| Male, n (%) | 290 (53.6) | 84 (53.8) | 53 (54.1) | 62 (50.4) | 91 (55.5) | 0.861 |
| BMI, kg/m² | 25.0 (22.7–27.8) | 25.9 (23.9–28.0) | 24.3 (21.5–27.1) | 26.8 (23.4–29.2) | 24.2 (21.5–27.0) | <0.001 |
| Hypertension, n (%) | 323 (59.7) | 88 (56.4) | 61 (62.2) | 85 (69.1) | 89 (54.3) | 0.058 |
| Diabetes, n (%) | 113 (20.9) | 38 (24.4) | 19 (19.4) | 25 (20.3) | 31 (18.9) | 0.640 |
| Dyslipidemia, n (%) | 488 (90.2) | 141 (90.4) | 88 (89.8) | 112 (91.1) | 147 (89.6) | 0.980 |
| Smoking, n (%) | 510 (94.3) | 150 (96.2) | 93 (94.9) | 117 (95.1) | 150 (91.5) | 0.301 |
| FPG, mmol/L | 7.4 (5.7–10.6) | 8.1 (6.2–12.6) | 6.4 (5.1–9.2) | 8.3 (6.7–12.0) | 6.2 (5.1–8.5) | <0.001 |
| HOMA-IR | 2.6 (1.4–4.4) | 4.3 (3.2–6.2) | 1.1 (0.6–1.7) | 4.5 (3.4–7.2) | 1.4 (0.8–1.9) | <0.001 |
| hs-CRP, mg/L | 2.0 (0.7–6.8) | 0.9 (0.5–1.6) | 11.6 (5.5–31.3) | 7.6 (4.7–16.9) | 0.7 (0.4–1.3) | <0.001 |
| LDL-C, mmol/L | 2.7 (2.0–3.5) | 2.8 (2.2–3.4) | 2.5 (1.9–3.5) | 2.8 (2.1–3.7) | 2.7 (2.1–3.4) | 0.418 |

Continuous variables: median (*IQR*), where M denotes the median; Kruskal–Wallis test. Categorical: n (%), chi-square test. Values follow the S7 Excel recomputation (hs-CRP I/T medians 11.6/7.6). M = IR high/inflammation low; I = IR low/inflammation high; T = both high; untyped = both low.

### S12. Adjusted logistic regression for polyvascular disease (n=541; main-text Table 2)

| **Variable** | *OR* (95% *CI*) | *P* |
| --- | --- | --- |
| M vs untyped | 1.44 (0.69–3.00) | 0.335 |
| I vs untyped | 0.99 (0.42–2.32) | 0.985 |
| T vs untyped | 3.39 (1.69–6.78) | <0.001 |
| Age per 10 years | 1.35 (1.03–1.78) | 0.032 |
| Male | 1.44 (0.85–2.44) | 0.175 |
| BMI per 1 kg/m² | 0.97 (0.91–1.03) | 0.321 |
| Smoking | 5.20 (0.67–40.33) | 0.115 |
| Hypertension | 0.96 (0.55–1.65) | 0.872 |
| Diabetes | 1.14 (0.62–2.10) | 0.663 |
| Coronary disease | 1.89 (0.98–3.64) | 0.056 |
| Dyslipidemia (Firth sensitivity) | 19.01 (1.21–299.66) | 0.036 |

Dyslipidemia was dropped from the main model (perfect separation), as in the main document Methods and S2; the Firth row is the penalised sensitivity estimate and is consistent with S2. Wide smoking interval reflects near-separation.
